# Renal function adjusted pTau217 improves diagnostic performance and cost-efficiency for detection of amyloid pathology

**DOI:** 10.64898/2026.12.15.26370568

**Authors:** Scott R. French, Summan Zahra, Haley E. Wiskoski, Juan C. Arias, Gavin C. Culwell, Cris E. Escareno, Paola Vidana, Xana Waughman, Francesca Vitali, Edward J. Bedrick, Raza Mushtaq, Maria Altbach, Jeffrey L. Dage, Nicholas J. Ashton, Steven Z. Rapcsak, Eric M. Reiman, Gene E. Alexander, Craig C. Weinkauf, The Health and Aging Brain Study (HABS-HD) Study Team, the Alzheimer’s Disease Neuroimaging Initiative

**Affiliations:** The Division of Vascular Surgery, University of Arizona, 1501 N. Campbell Ave., Tucson, Arizona 85724, USA; Department of Biomedical Engineering, University of Arizona, 1127 E. James E. Rogers Way, Tucson, Arizona 85721, USA; Department of Neurology, University of Arizona, 1501 N. Campbell Ave., Tucson, Arizona 85724, USA; Center for Innovation in Brain Science, University of Arizona, 1230 N. Cherry Ave., Tucson, Arizona 85721, USA; Department of Epidemiology and Biostatistics, University of Arizona, 1230 N. Cherry Ave., Tucson, Arizona 85721, USA; Department of Neuroradiology, Barrow Neurological Institute, 2910 N. 3rd Ave., Phoenix, Arizona 85013, USA; Department of Medical Imaging, University of Arizona, 1501 N. Campbell Ave., Tucson, Arizona 85724, USA; Department of Neurology, Indiana University, 355 W 16th St., Indianapolis, Indiana 46202, USA; Department of Psychiatry and Neurochemistry, University of Gothenburg, Mölndal, Blå Stråket 15 SE-413 45 Göteborg, Sweden; Banner Sun Health Research Institute, 10515 W Santa Fe Dr., Sun City, Arizona 85351, USA; Banner Alzheimer’s Institute, 901 E Willetta St., Phoenix, Arizona 85006, USA; University of Arizona College of Medicine, 475 N. 5th Street, Phoenix, Arizona 85004, USA; Department of Psychology, University of Arizona, 1503 E. University Blvd., Tucson, Arizona 85721, USA; Department of Speech, Language, & Hearing Sciences, University of Arizona, 1131 E. 2nd Street, Tucson, Arizona 85721, USA; Arizona Alzheimer’s Consortium, 4745 N. 7th St., Ste. 105, Phoenix, Arizona 85014, USA; Department of Psychiatry, University of Arizona, 1501 N. Campbell Ave., Tucson, Arizona 85724, USA; Evelyn F. McKnight Brain Institute, University of Arizona, 1333 N. Martin Ave., Tucson, Arizona 85719, USA; Neuroscience and Physiological Sciences Interdisciplinary Programs, University of Arizona, 1548 E. Drachman Street, Tucson, Arizona 85721, USA

**Keywords:** Alzheimer’s disease, renal dysfunction, chronic kidney disease, biomarkers, plasma, amyloid PET, plasma pTau217

## Abstract

**BACKGROUND:** Renal dysfunction is associated with increased pTau217, but it remains unclear whether adjustment for differences in renal function improves clinical interpretation of pTau217.

**METHODS:** We assessed data from five independent cohorts with varying degrees of renal dysfunction: Health and Aging Brain Study: Health Disparities (HABS-HD, N=1736), Wisconsin Registry for Alzheimer’s Prevention (WRAP, N=301), Alzheimer’s Disease Neuroimaging Initiative (ADNI, N=372) Carotids and Minds (CAM, N=169) and the Mayo Clinic Study of Aging (MCSA, N=202). pTau217 was adjusted for eGFR using residuals derived from log-log regression models. Diagnostic accuracy of pTau217 and eGFR-adjusted pTau217 for Aβ PET was assessed using ROC curves.

**RESULTS:** 2780 participants were assessed (mean [SD] age 68.9 [9.8], 59.3% female, 20.5% Black, 21.6% Hispanic, 15.9% CKD). Lower eGFR was associated with increased pTau217 (β= - 0.99, 95% CI [-1.14 – -0.83], P<0.0001), but not Aβ PET (P=0.97). eGFR-adjusted pTau217 improved diagnostic performance (ΔAUC=0.8%) and decreased the need for confirmatory Aβ PET scans by 4.4%, leading to increased cost-efficiency relative to unadjusted pTau217 (- $244,084.68 per 1000 cases). Most improvement associated with eGFR-adjusted pTau217 was observed in patients with CKD (ΔAUC: 2.1%, 63.2% reduction in false positives, 10.9% reduction in intermediate cases, -$1,316,293.93 cost reduction per 1000 CKD cases). AUC improved by 3.3% in the MCSA validation cohort.

**DISCUSSION:** pTau217 adjustment for eGFR improved classification of Aβ positivity and cost-efficiency, with most improvement seen in patients with CKD. eGFR-adjusted pTau217 may be useful in real-world aging and vascular patient populations that have a CKD prevalence of 20-30% or greater.

## 1 BACKGROUND

Alzheimer’s disease (AD) affects an estimated 33-39 million adults worldwide.[1] Blood biomarkers have emerged as noninvasive tools to detect AD prior to cognitive deterioration, marking a transformative shift in AD diagnostics.[2–7] Plasma pTau217 is the most accurate blood biomarker of early AD, demonstrating strong concordance with gold-standard positron emission tomography (PET) biomarkers and an 80% reduction in the need for confirmatory PET scans.[2–7] With advances in disease-modifying therapies for early AD[8, 9], the role of pTau217 is expected to grow as an accurate, noninvasive tool to help stratify patients that may benefit from these therapies.

Despite high diagnostic performance in predicting AD pathology, interpretation of pTau217 may be influenced by differences in renal function, commonly measured using estimated glomerular filtration rate (eGFR).[10–17] The Mayo Clinic Study of Aging recently demonstrated that 30% of participants with chronic kidney disease (CKD) have false-positive pTau217 results compared with 7% of participants without CKD.[13] However, despite strong correlations between pTau217 and renal function, some studies have reported that renal function has no effect on the relationship between pTau217 and amyloid-beta (Aβ) positivity.[11, 12] These discordant results may be reflective of the low prevalence of CKD (<5%) within highly selected cohorts used to validate pTau217 relative to the general aging and vascular populations in the United States, which are estimated to have a higher CKD burden of 20-30%.[18] Overall, these mixed results highlight the need for further investigation of the influence of renal function on interpretation of pTau217 as this blood biomarker is utilized in real-world aging cohorts.

Our cross-sectional study aimed to evaluate the contribution of renal function to pTau217 in 2780 participants drawn from five independent cohorts with varying degrees of renal dysfunction (5.6%–42.6% CKD). In addition, we adjusted pTau217 for variations in renal function and compared diagnostic performance for Aβ PET positivity and estimated costs of misclassification between unadjusted pTau217 and eGFR-adjusted pTau217.

## 2 METHODS

### 2.1 Study Design and Participants

#### Health and Aging Brain Study: Health Disparities (HABS-HD)

HABS-HD is a longitudinal single-center study that investigates AD progression across communities in Fort Worth, Texas.[19–21] Exclusion criteria for HABS-HD include traumatic brain injury within 12 months of enrollment and severe medical conditions that could impact cognition. HABS-HD participants (N=1736) with pTau217, creatinine, and Aβ PET were included (eFigure 1).

#### Wisconsin Registry for Alzheimer’s Prevention (WRAP)

WRAP is a single-center longitudinal cohort of asymptomatic participants with a high prevalence of AD family history.[22] Exclusion criteria for WRAP include clinical diagnoses of dementia, neurological disorders and end-stage renal disease (ESRD).[22] WRAP participants with pTau217, creatinine, and Aβ PET (N=301) were included (eFigure 1).

#### Alzheimer’s Disease Neuroimaging Initiative (ADNI)

ADNI (adni.loni.usc.edu) was launched in 2003 as a public-private partnership, led by Principal Investigator Michael W. Weiner, MD. The primary goal of ADNI has been to test whether serial imaging, other biological markers, and clinical and neuropsychological assessment can be combined to measure the progression of mild cognitive impairment and AD. Exclusion criteria for ADNI include neurological diseases other than AD, contraindications to MRI/PET, and ESRD. Participants with pTau217, creatinine, and Aβ PET (N=372) were included (eFigure 1).

### Carotids and Minds (CAM)

CAM is a longitudinal observational cohort of adults aged 50-85 recruited from vascular surgery and cardiology clinics in Tucson, Arizona, to investigate the effect of vascular diseases and risk factors on AD risk.[23–25] Eligibility criteria include ≥2 vascular risk factors or diseases and/or a clinical diagnosis of carotid stenosis. Prior diagnoses of dementia, neurological disorders, recent (<6 months) stroke or transient ischemic attack, and end-stage renal disease (ESRD) were exclusionary. Participants with pTau217 and creatinine (N=169) were included (eFigure 1).

### Mayo Clinic Study of Aging (MCSA) and Alzheimer’s Disease Research Center (ADRC)

Participants with pTau217, creatinine measurements, and Aβ PET (N=202) were retrospectively selected from the MCSA and the Mayo Clinic ADRC in Rochester, Minnesota. The MCSA is a population-based study examining long-term cognitive aging in adults to study prevalence, incidence, and risk factors of mild cognitive impairment (MCI) and dementia.[26] The Mayo Clinic ADRC is a longitudinal study of participants referred to the Mayo Clinic behavioral neurology practice. Participants were selected to yield a range of cognitive function. No comorbidities or other clinical information were used as exclusion criteria.

### Ethics Statement

All study procedures were approved by institutional review boards (IRB) at each site/institution. All participants gave written informed consent in accordance with the Declaration of Helsinki.

### 2.2 Creatinine Quantification

Creatinine was quantified in CAM by testing 60 μL of lithium heparin (LiHep) plasma in duplicate using the i-STAT1. In HABS-HD, ADNI, WRAP, and MCSA, serum creatinine was assessed in singlicate using Roche cobas c analyzers. eGFR was calculated with the 2021 CKD-EPI creatinine equation without race. Participants with an eGFR<60 mL/min/1.73m^2^ were classified as having CKD.

### 2.3 Plasma pTau217 measurement

ALZpath pTau217 was quantified in duplicate in HABS-HD, WRAP, and MCSA using EDTA plasma, and in CAM using LiHep plasma with Quanterix Simoa. The average pTau217 concentrations from duplicate trials were used for the analyses. In ADNI, pTau217 was quantified using the Fujirebio Lumipulse G assay on a Fujireibio G1200.

### 2.4 Plasma pTau217 adjustment for renal function

eGFR adjustment of pTau217 was performed by extracting residuals from a log-log linear regression model with pTau217 as the outcome and eGFR as the predictor. Unadjusted pTau217 concentrations were used as predictors in the individual cohorts, while pTau217 values from

HABS-HD, ADNI, WRAP, and CAM were natural log transformed and z-standardized to create a discovery cohort. The following equation for calculation of eGFR-adjusted pTau217 was derived from the combined discovery cohort:

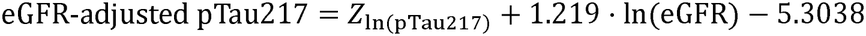

In the individual cohorts, mean pTau217 was added to the residuals. Three-range cutoffs for Aβ PET positivity were computed for unadjusted pTau217 and eGFR-adjusted pTau217 by selecting an upper cutoff with 95% specificity and a lower cutoff with 95% sensitivity as previously described (eTable 1).[4] The equation derived from the discovery cohort was applied to the independent MCSA validation cohort to validate eGFR-adjusted pTau217.

### 2.5 Aβ PET

In HABS-HD and ADNI, Aβ PET imaging was conducted (HABS-HD: [^18^F] florbetaben, 8.1 mCi; ADNI: [^18^F] florbetapir, 10.0 mCi) following ADNI3 protocols.[20] In WRAP and MCSA, PET imaging was conducted for Aβ ([^12^C] PiB, 10.0 mCi). Image processing was performed as previously described.[27–29] Normalization to cerebellar gray matter was conducted to obtain global Aβ standardized uptake value ratios (SUVRs) in HABS-HD, ADNI, and MCSA.[27, 30] In WRAP, the global Aβ distribution volume ratio (DVR) was estimated using Logan graphical analysis.[31] For harmonization purposes, global Aβ positivity was defined as >23 centiloids[32, 33], corresponding to SUVR >1.10 (HABS-HD), SUVR >1.11 (ADNI), DVR >1.2 (WRAP), SUVR >1.49 (MCSA, eTable 1). PET was not performed in CAM.

### 2.6 Statistical Analysis

The relationship between pTau217 and eGFR was investigated using log-log regressions with and without adjustment for covariates (age, sex, race, ethnicity, BMI (not recorded in ADNI), Apolipoprotein E *ε4* (*APOE4)* carriership, hypertension, hyperlipidemia, diabetes, smoking (not recorded in ADNI/WRAP), stroke, cognitive status, interval between pTau217 and creatinine measurement, and global Aβ centiloids (not recorded in CAM). One-way ANOVAs and linear regressions adjusted for covariates were performed to investigate pTau217 levels across CKD stages.

Performance of unadjusted pTau217 was compared to eGFR-adjusted pTau217 by assessing area under the curve (AUC) from models adjusted for age, sex, race, ethnicity, and *APOE*4 carriership. AUCs of eGFR-adjusted pTau217 were also compared to unadjusted pTau217 in patients with and without CKD.

The pTau217/PET interval was large for WRAP and ADNI (Table 1), so we stratified participants based on a cutoff of 90 days and compared diagnostic performance of unadjusted pTau217 and eGFR-adjusted pTau217 for Aβ PET between the stratified groups. Similarly, we compared diagnostic performance of eGFR-adjusted pTau217 for Aβ PET between participants stratified by a pTau217/creatinine interval cutoff of 90 days.

**Table 1:** Summary of Combined Discovery Cohort Demographics.

| **Characteristic** | **Combined Cohort (N=2578)** |
|---|---|
| **Age** | 68.3 (9.5) |
| **Range** | 46–98 |
| **Female** | 1572 (61.0) |
| **Education Years** | 14.5 (3.8) |
| **Race** |  |
| **White** | 1991 (77.2) |
| **Black** | 567 (22.0) |
| **Asian** | 13 (0.5) |
| **Alaska Native** | 7 (0.3) |
| **Hispanic** | 601 (23.3) |
| **APOE4 Carrier** | 833 (32.3) |
| **MCI/AD<sup>*a*</sup>** | 722 (28.0) |
| **Aβ PET Positive<sup>*bc*</sup>** | 586 (22.7) |
| **Days Between pTau217 & Aβ PET<sup>*c*</sup>** | 693.6 (1305) |
| **Range\*** | 0–7012 |
| **Hypertension<sup>*d*</sup>** | 1557 (60.4) |
| **Hyperlipidemia<sup>*d*</sup>** | 1703 (66.1) |
| **Diabetes<sup>*d*</sup>** | 563 (21.8) |
| **Stroke<sup>d</sup>** | 121 (4.7) |
| **CKD<sup>e</sup>** | 355 (13.8) |
| **Creatinine (mg/dL)** | 0.92 (0.31) |
| **Range** | 0.4–7.69 |
| **eGFR (mL/min/1.73m<sup>2</sup>)** | 79.7 (17.4) |
| **Range** | 6–119 |
| **≥90 (CKD Stage 1)** | 901 (34.9) |
| **60–89 (CKD Stage 2)** | 1322 (51.3) |
| **30–59 (CKD Stage 3)** | 341 (13.2) |
| **15–29 (CKD Stage 4)** | 12 (0.5) |
| **<15 (CKD Stage 5)** | 2 (0.1) |
| **Days Between pTau217 & eGFR** | 547.9 (1411) |
| **Range** | 0–7012 |

Continuous data are shown as mean (SD), while categorical data are shown as count (%). The discovery cohort consisted of pooled data from HABS-HD, ADNI, WRAP, and CAM. <sup>a</sup>Defined by clinical diagnosis and/or cognitive impairment as assessed by the Clinical Dementia Rating or the Montreal Cognitive Assessment. <sup>b</sup>Defined by Aβ PET centiloids >23. <sup>*c*</sup>Calculation performed based on 2314 participants with Aβ PET imaging available. Aβ PET was not performed in CAM. <sup>d</sup>Defined by the presence of a clinical diagnosis or taking associated medications. <sup>e</sup>Defined by eGFR<60 mL/min/1.73m<sup>2</sup>. Abbreviations: APOE4, apolipoprotein E ε4; MCI, mild cognitive impairment; AD, Alzheimer’s disease; Aβ, amyloid-beta; PET, positron emission tomography; CKD, chronic kidney disease; eGFR, estimated glomerular filtration rate; HABS-HD, Health and Aging Brain Study: Health Disparities; WRAP, Wisconsin Registry for Alzheimer’s Prevention; ADNI, Alzheimer’s Disease Neuroimaging Initiative; CAM, Carotids and Minds.

To evaluate clinical implications of eGFR-adjusted pTau217, we performed a cost-based analysis of misclassification, which has been previously described in detail.[34] Briefly, we counted false positives, false negatives, and intermediate cases for unadjusted pTau217 and eGFR-adjusted pTau217 based on three-range cutoffs.[34] The projected cost of false positives resulting in unnecessary monoclonal antibody treatment (based on 18-month wholesale pricing), opportunity cost of false negatives, and intermediate cases resulting in confirmatory PET imaging was estimated at $30000, $8000, and $4000, respectively.[34] Cost-efficiency was compared between pTau217 and eGFR-adjusted pTau217.

A p-value <0.05 was considered statistically significant. Data were analyzed using R Studio (2023.12.1+402) and visualized using GraphPad Prism version 10.5.0 (673) by SRF.

## 3 RESULTS

### 3.1 Participant Characteristics

The discovery cohort contained 2578 participants with a mean (SD) age of 68.3 (9.5) years and contained 1572 (61%) females (Table 1). Furthermore, 567 (22.0%) and 601 (23.3%) of the cohort identified as Black or Hispanic, respectively (Table 1). The discovery cohort had a mean (SD) eGFR of 79.7 (17.4) mL/min/1.73m^2^ and 355 (13.8%) participants had CKD. MCSA contained 202 participants with a mean (SD) age of 78.0 (8.7) years and contained 76 (37.6%) females (eTable 2). The individual cohorts had various degrees of renal dysfunction; MCSA had the highest prevalence of renal dysfunction (N=86, 42.6%) followed by CAM (N=42, 24.9%), ADNI (N=88, 23.7%), HABS-HD (N=208, 12.0%), and WRAP (N=17, 5.6%, Table 1). A full summary of participant characteristics in Table 1 and eTable 2.

### 3.2 Association Between Renal Function, Plasma pTau217, and Aβ PET

After adjustment, lower eGFR was associated with increased pTau217 in the combined cohort and in HABS-HD, ADNI, and CAM (Combined cohort: β= -0.92, 95% CI [-1.08 – -0.77], P<0.0001; HABS-HD: β= -1.09, 95% CI [-1.24 – -0.93], P<0.0001; ADNI: β= -0.58, 95% CI [-0.82 – -0.32], P<0.0001; CAM: β= -1.23, 95% CI [-1.61 – -0.86], P<0.0001; Figure 1), but not in WRAP (WRAP: β= -0.43, 95% CI [-0.95 – 0.11], P=0.12; Figure 1). Similarly, pTau217 increased with CKD stages in the combined cohort, HABS-HD, ADNI, and CAM, but not in WRAP (Combined cohort: P<0.0001; HABS-HD: P<0.0001; WRAP: P=0.16; ADNI: P=0.0002; CAM: P<0.0001; Figure 1).

**Figure 1.**
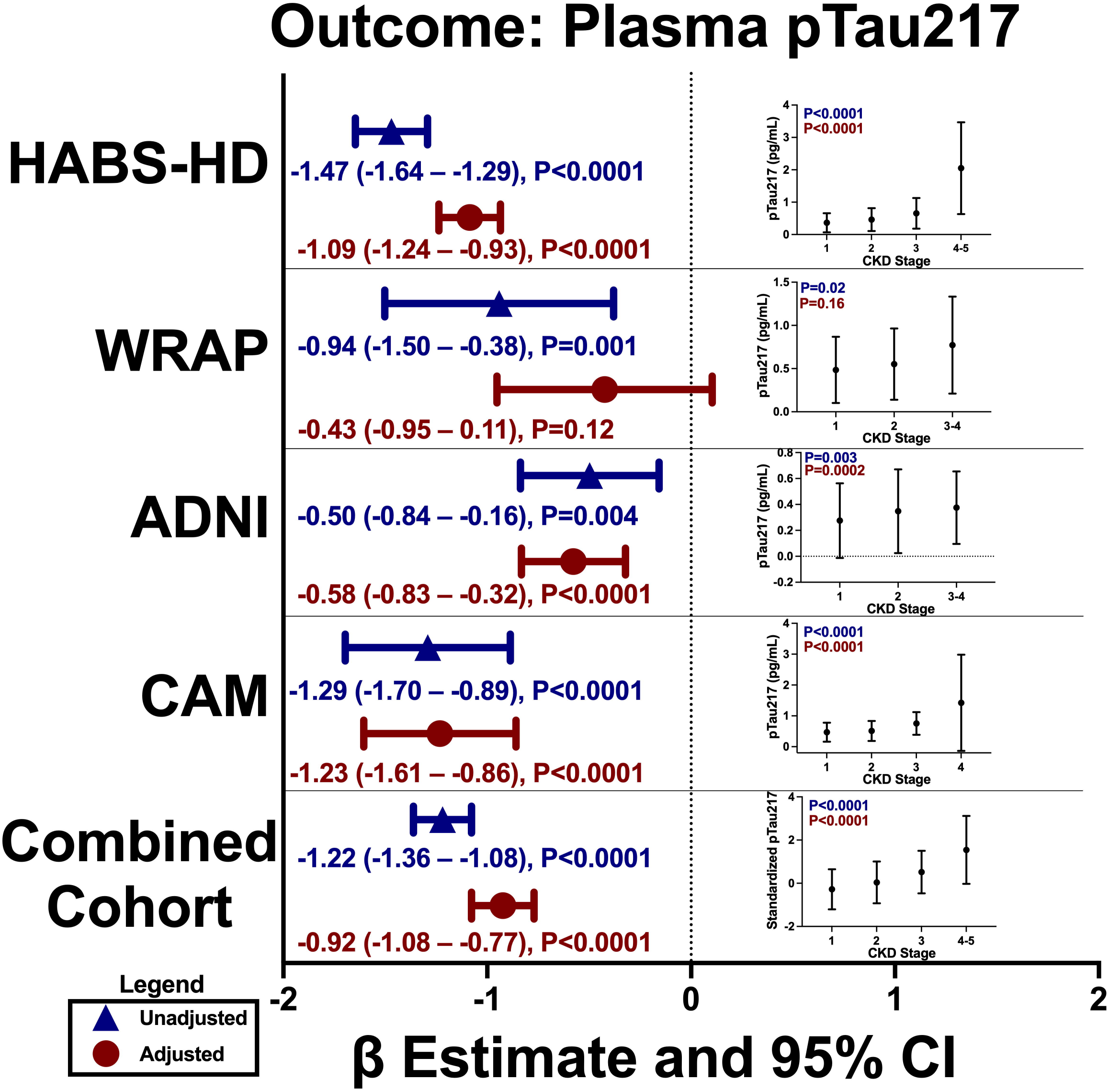
Differences in renal function correlate with plasma pTau217. Forest plot depicts cohort-specific associations between eGFR and pTau217 in unadjusted (blue) and adjusted (red) linear regression analyses. Dots/triangles represent the eGFR beta-estimate and bars represent 95% confidence intervals. Insets depict pTau217 levels stratified by CKD stage, assessed using ANOVA and linear regression. Dots represent the mean and bars represent standard deviation. Adjusted regression analyses included the following covariates: age, sex, race, ethnicity, BMI (not recorded in ADNI), APOE4 carriership, hypertension, hyperlipidemia, diabetes, smoking (not recorded in ADNI/WRAP), stroke, cognitive status, interval between pTau217 and creatinine, and global Aβ SUVR/DVR (not recorded in CAM). Abbreviations: HABS-HD, Health and Aging Brain Study: Health Disparities; WRAP, Wisconsin Registry for Alzheimer’s Prevention; ADNI, Alzheimer’s Disease Neuroimaging Initiative; CAM, Carotids and Minds; CKD, chronic kidney disease; eGFR, estimated glomerular filtration rate; BMI, body mass index; APOE4, apolipoprotein E ε4; Aβ, amyloid-beta, SUVR, standardized uptake value ratio; DVR, distribution volume ratio.

We further assessed pTau217 levels across the spectrum of CKD, stratified by Aβ PET status. pTau217 was elevated in Aβ positive participants independent of CKD (P<0.0001; eFigure 2). In HABS-HD, ADNI and the combined cohort, pTau217 significantly increased with CKD stages in Aβ negative and Aβ positive participants (P<0.0001; eFigure 2). In WRAP, pTau217 levels significantly increased with CKD stages only within adjusted analyses of Aβ positive participants (WRAP Aβ positive: P=0.048; WRAP Aβ negative: P=0.31; eFigure 2). Aβ negative participants with advanced CKD had pTau217 levels similar to those of Aβ positive participants (P=0.85; eFigure 2).

Next, we assessed the relationship between eGFR and Aβ PET to explore if differences in renal function contribute to elevated brain amyloid pathology. After adjustment, eGFR was not associated with Aβ centiloids (Combined cohort: β= 0.003, 95% CI [-0.16 – 0.17], P=0.97; HABS-HD: β= -0.09, 95% CI [-0.29 – 0.10], P=0.35; WRAP: β= -0.12, 95% CI [-0.72 – 0.49], P=0.71; ADNI: β= 0.16, 95% CI [-0.25 – 0.57], P=0.44; eFigure 3). Similarly, Aβ centiloids were unchanged across the spectrum of CKD after adjustment (P>0.05; eFigure 3).

### 3.3 Effects of Adjustment for Renal Function on Plasma pTau217 Prediction of Aβ PET and Estimated Economic Cost of Misclassification in the Discovery and Validation Cohorts

pTau217 was adjusted for differences in renal function by extracting residuals from a log-log regression model. Log-log regression appeared to better explain the variance in pTau217 due to renal function relative to simple linear regression (eFigure 4). eGFR-adjusted pTau217 was unaffected by differences in renal function (P range: 0.90–0.99) and had strong correlation with unadjusted pTau217 (Pearson r range: 0.86–0.99, P<0.0001; eFigure 5).

We compared diagnostic performance and potential cost of unadjusted pTau217 to eGFR-adjusted pTau217, using three-range cutoffs for Aβ positivity (eTable 1). While not statistically significant, higher AUC was observed for eGFR-adjusted pTau217 in all cohorts (Figure 2, eTable 3). This increase in AUC was independent of pTau217/PET interval, though overall performance of both pTau217 and eGFR-adjusted pTau217 were higher in patients with a pTau217/PET interval of less than >90 days (eFigure 6). Increases in AUC associated with eGFR adjustment were greatest in the combined cohort, HABS-HD, and ADNI, while changes were minimal-none in WRAP, which has a relatively low prevalence of CKD (N=17, 5.6%; Figure 2, eTable 3). pTau217 adjustment for eGFR also reduced intermediate classification (i.e., need for confirmatory Aβ PET scans) by 4.4% in the combined discovery cohort (eTable 3, eTable 4). In the MCSA validation cohort, AUC improved by 3.32% and intermediate classification was reduced by 5.9% relative to unadjusted pTau217 (eFigure 7, eTable 3, eTable 4).

**Figure 2.**
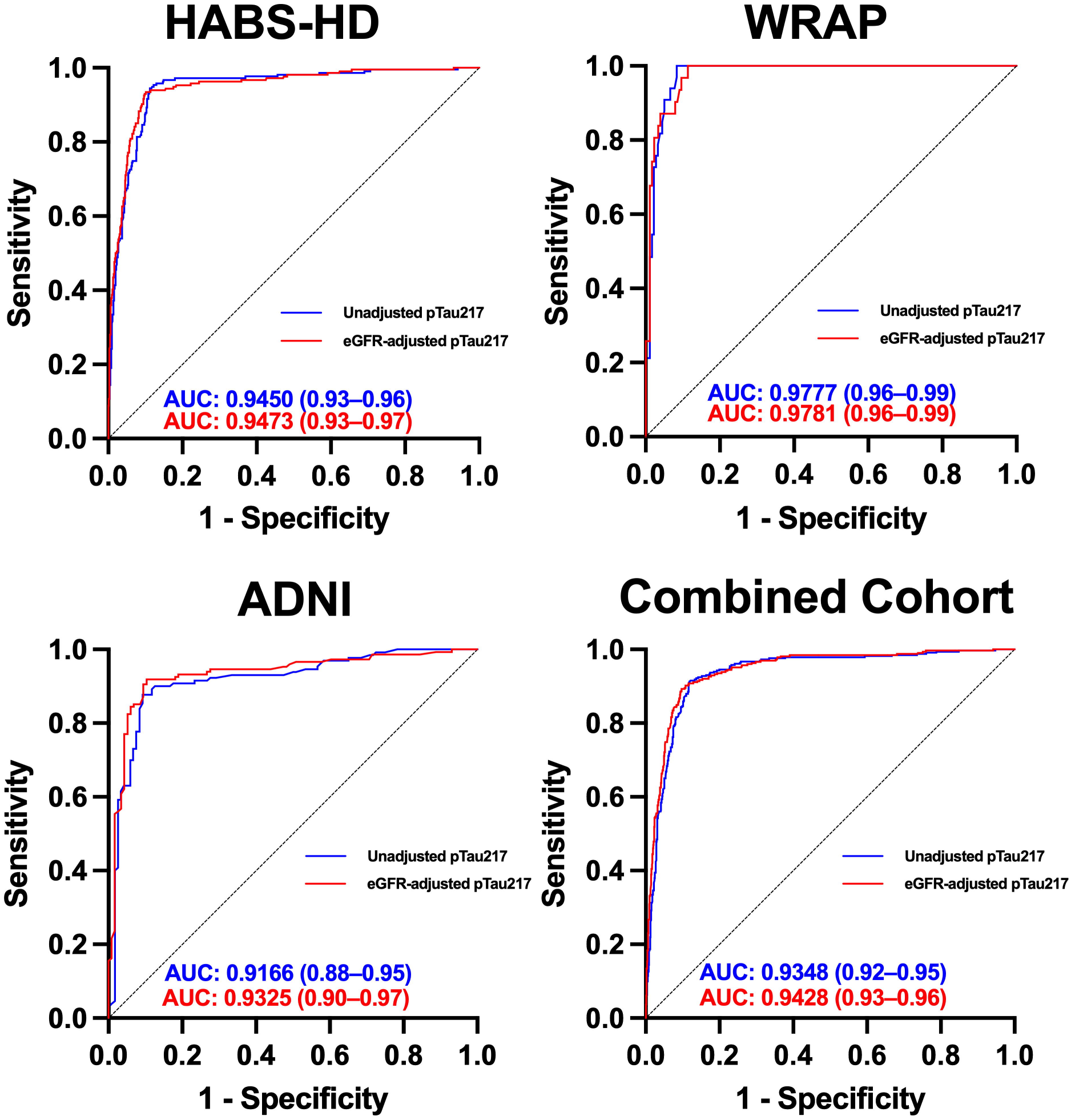
pTau217 adjustment for renal function improves discriminative accuracy for **A**β **PET.** Receiver operating characteristic curves derived from logistic regression analyses adjusted for age, sex, race, ethnicity, and APOE4 carriership are shown for unadjusted pTau217 (blue) and eGFR-adjusted pTau217 (red) within each cohort. Abbreviations: Aβ, amyloid-beta; PET, positron emission tomography; HABS-HD, Health and Aging Brain Study: Health Disparities; WRAP, Wisconsin Registry for Alzheimer’s Prevention; ADNI, Alzheimer’s Disease Neuroimaging Initiative; APOE4, apolipoprotein E ε4.

We observed a dose-dependent relationship between CKD prevalence and estimated economic benefit of eGFR-adjusted pTau217, which was driven by reduced false positive and intermediate cases (ADNI: -$177,419.36 per 1000 cases; HABS-HD: -$190,091.94 per 1000 cases; WRAP: -$93,023.25 per 1000 cases; Combined cohort: -$244,084.68 per 1000 cases; Figure 3, eTable 4).

**Figure 3.**
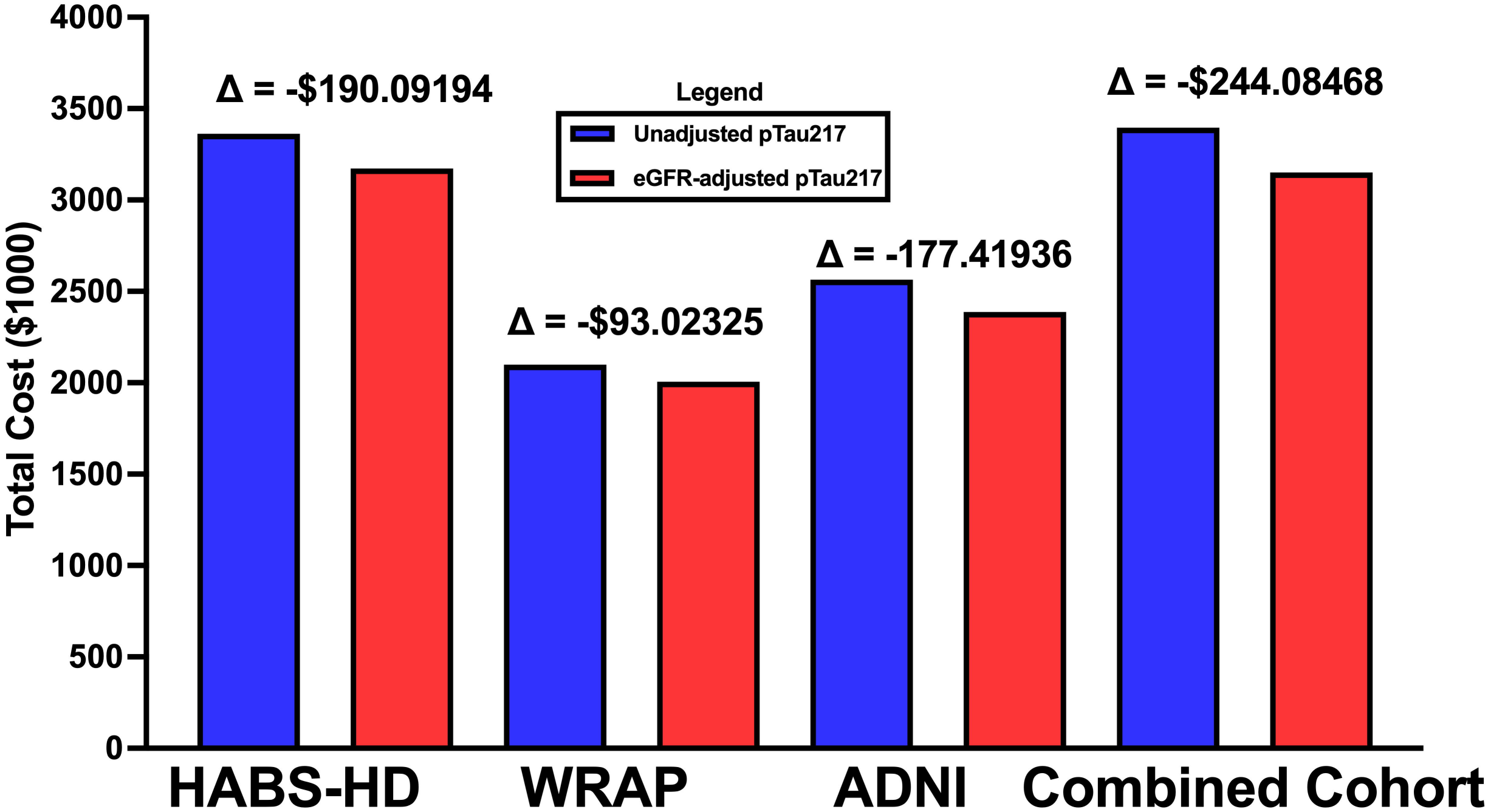
pTau217 adjustment for renal function reduces estimated cost of diagnostic misclassification. Bar graph depicts total cost of misclassification per 1000 cases for unadjusted pTau217 (blue) and eGFR-adjusted pTau217 (red) within each cohort. Cost calculation included false positives leading to unnecessary monoclonal antibody treatment ($30,000), opportunity-cost of false negatives ($8,000), and intermediate results requiring confirmatory testing ($4,000). Abbreviations: eGFR, estimated glomerular filtration rate; HABS-HD, Health and Aging Brain Study: Health Disparities; WRAP, Wisconsin Registry for Alzheimer’s Prevention; ADNI, Alzheimer’s Disease Neuroimaging Initiative.

### 3.4 Sensitivity Analyses

When stratifying patients by CKD status, those with CKD demonstrated the greatest benefit in diagnostic performance from eGFR-adjusted pTau217 (ΔAUC: 2.1%, 63.2% reduction in false positive cases, 10.9% reduction in intermediate cases; Figure 4). There was a small increase in cost efficiency associated with eGFR-adjusted pTau217 in patients without CKD (-$55,343.52 per 1000 cases, Figure 4). However, use of eGFR-adjusted pTau217 considerably increased cost-efficiency in patients with CKD (-$1,316,293.93 [-31.1%] per 1000 CKD cases, Figure 4).

**Figure 4.**
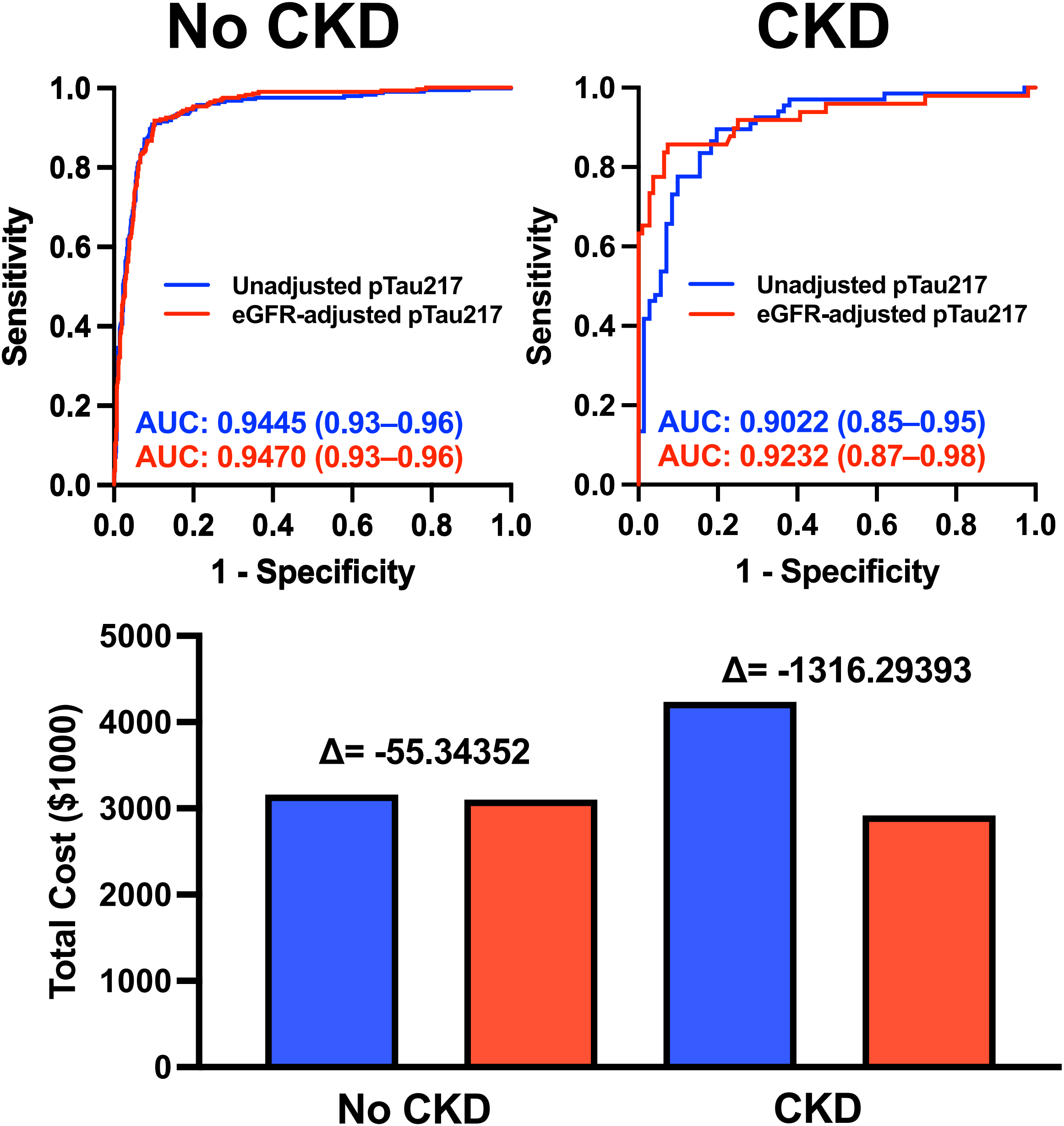
Improvement in diagnostic performance for Aβ PET positivity and cost efficiency associated with eGFR-adjusted pTau217 is greatest in patients with CKD. Receiver operating characteristic curves derived from logistic regression analyses adjusted for age, sex, race, ethnicity, and APOE4 carriership are shown for the combined cohort stratified by CKD status. Bar graph depicts total cost of misclassification per 1000 cases for unadjusted pTau217 (blue) and eGFR-adjusted pTau217 (red) within the combined cohort stratified by CKD status. Cost calculation included false positives leading to unnecessary monoclonal antibody treatment ($30,000), opportunity-cost of false negatives ($8,000), and intermediate results requiring confirmatory testing ($4,000). Abbreviations: CKD, chronic kidney disease. Aβ, amyloid-beta; eGFR, estimated glomerular filtration rate; PET, positron emission tomography; APOE4, apolipoprotein E ε4.

We performed a sensitivity analysis to explore how the interval between pTau217 and creatinine assessments may affect diagnostic performance of eGFR-adjusted pTau217. When stratifying the combined cohort based on a cutoff of 90 days, eGFR-adjusted pTau217 demonstrated high diagnostic performance for Aβ PET positivity in both temporally matched and unmatched samples (eFigure 8).

## 4 DISCUSSION

In this cross-sectional multi-cohort study of patients with varying degrees of renal dysfunction, we investigated how differences in renal function affect plasma pTau217 levels and how adjustment for eGFR affects the diagnostic performance of pTau217 for prediction of Aβ pathology. Lower eGFR was associated with increased pTau217 levels independent of Aβ PET in all cohorts except for WRAP (which had the lowest prevalence of renal dysfunction). In addition, pTau217 adjustment for eGFR improved diagnostic performance and reduced the need for confirmatory PET scans, leading to increased cost-efficiency. The greatest benefits of eGFR-adjusted pTau217 were observed in patients with CKD and were consistent in the independent MCSA validation cohort.

Our study found negative associations between eGFR and pTau217 which was not observed for Aβ PET, indicating that differences in renal function may influence the association of plasma pTau217 with Aβ pathology. These data are consistent with past studies which found that eGFR is not associated with incident dementia risk[35, 36] or Aβ deposition[37] despite significant negative associations with AD blood biomarkers. Furthermore, the effect of eGFR on pTau217 was strongest in the cohorts with the highest prevalence of CKD, highlighting limitations of past studies with a low prevalence of renal dysfunction.[11, 12, 38, 39]

To account for the effect of renal function on pTau217, we adjusted pTau217 levels for eGFR by extracting residuals from a log-log regression model. This technique eliminated the associated of eGFR with pTau217 and improved diagnostic accuracy for Aβ PET positivity and cost-efficiency without the need for tau ratios or CKD-specific cutoffs.[14, 34] A greater benefit was observed in those with CKD. In patients with CKD, eGFR-adjusted pTau217 was associated with a 63.2% reduction in false positive cases, 10.9% reduction in intermediate cases, and a 31.1% cost reduction, while minimal beneficial effects were seen in patients without CKD. Although the benefits of eGFR-adjusted pTau217 are greatest for patients with CKD, this suggests that eGFR must be quantified in all patients to determine CKD status. Past studies have shown that a prior CKD diagnosis is unreliable as a sole indicator of renal dysfunction in community-dwelling patients, as 50-70% of CKD cases can be missed without quantifying eGFR.[40–42] Collectively, our results demonstrate that accounting for differences in renal function may be useful to reduce diagnostic uncertainty and economic cost of pTau217 as its use is expanded to real-world patient populations that have a high prevalence of CKD.

Although pTau217 had strong diagnostic performance in our study, the data demonstrate that ∼50% of the cohort would require a confirmatory PET scan, which is considerably higher than pTau217 validation studies (∼20%).[4] pTau217 was originally validated in memory clinic cohorts of patients with a low prevalence of CKD (<5%), cardiovascular risk factors/diseases, and stroke,[4, 7] all of which were later found to significantly affect plasma pTau217 levels.[15, 23, 43] As clinical use of pTau217 continues to increase, these data reflect the need for further investigation into other factors affecting pTau217 cutoffs in cohorts with a high rate of comorbidities reflective of the general population.

Previous studies exploring the effect of renal function on pTau217 have been limited by small sample sizes of participants with CKD that are not representative of the degree of renal dysfunction present in the general older adult population.[11, 12, 14, 38, 39] Our study addressed limitations of current published work by inclusion of a large, diverse sample of participants with varying degrees of renal dysfunction. However, our study has some limitations: **1)** There was limited enrollment of individuals with advanced CKD (stages 4-5). Future studies should tailor recruitment to patients with advanced CKD, as our data suggests that this population may derive the most benefit from eGFR-adjusted pTau217. **2)** Creatinine and pTau217 were assessed at different timepoints in ADNI and WRAP, potentially contributing non-biological variation to eGFR-adjusted pTau217. We attempted to address this limitation by including the pTau217/creatinine interval as a covariate in analyses and performed a sensitivity analysis demonstrating that eGFR-adjusted pTau217 had strong diagnostic performance in participants with pTau217/creatinine intervals >90 days (eFigure 7). **3)** Our study utilized two pTau217 assays: ALZpath (HABS-HD, CAM, MCSA, WRAP) and Lumipulse (ADNI), which are known to have significant differences in concentration.[5] To address this limitation, we performed eGFR-adjusted pTau217 calculations in each individual cohort in addition to the harmonized dataset and found improved diagnostic performance using both assay platforms.

In summary, our study found that differences in renal function can influence clinical interpretation of plasma pTau217. Accounting for eGFR reduces diagnostic uncertainty (and associated costs) of pTau217 for Aβ PET positivity, with nearly all benefits observed in patients with CKD. Our data indicate that accounting for renal function may be important for accurate interpretation of pTau217 in real-world aging and vascular populations, where CKD prevalence is >20%.

## Data Availability

HABS-HD (University of North Texas), ADNI, and WRAP (University of Wisconsin-Madison) data are available upon request at https://loni.usc.edu/. The MCSA data are available to qualified academic and industry researchers upon request to the MCSA executive committee. All requests for MCSA data are subject to review for eligibility and completion of a data sharing agreement is required. The deidentified CAM data (UA) utilized in the analyses for this study will be made available upon reasonable request to the corresponding author (CW) and receipt of a signed data access agreement form.

## ACKNOWLEDGEMENTS

CAM was supported by grants from the National Institute on Aging R01AG070987, R01AG094088, P30AG072980, U24AG082930, National Heart, Lung, and Blood Institute (R01HL159200), State of Arizona Department of Health Services, Arizona Biomedical Research Commission (CTR056039 and CTR056056), Doris Duke Foundation, University of Arizona Health Sciences Career Development Award, and private research funding through the Richard and Jan Highberger award. HABS-HD was supported by the National Institute on Aging (R01AG054073, R01AG058533, R01AG070862, P41EB015922 and U19AG078109). ADNI was supported by the National Institute on Aging (U19AG024904). The ADNI grantee organization is the Northern California Institute for Research and Education. ADNI was also supported by the National Institute of Biomedical Imaging and Bioengineering, the Canadian Institutes of Health Research, and private sector contributions through the Foundation for the National Institutes of Health including generous contributions from the following: AbbVie, Alzheimer’s Association; Alzheimer’s Drug Discovery Foundation; Araclon Biotech; BioClinica, Inc.; Biogen; BristolMyers Squibb Company; CereSpir, Inc.; Cogstate; Eisai Inc.; Elan Pharmaceuticals, Inc.; Eli Lilly and Company; EuroImmun; F. Hoffmann-La Roche Ltd and its affiliated company Genentech, Inc.; Fujirebio; GE Healthcare; IXICO Ltd.; Janssen Alzheimer Immunotherapy Research & Development, LLC.; Johnson & Johnson Pharmaceutical Research & Development LLC.; Lumosity; Lundbeck; Merck & Co., Inc.; Meso Scale Diagnostics, LLC.; NeuroRx Research; Neurotrack Technologies; Novartis Pharmaceuticals Corporation; Pfizer Inc.; Piramal Imaging; Servier; Takeda Pharmaceutical Company; and Transition Therapeutics. WRAP was supported by the National Institute on Aging (R01AG027161, R01AG021155, R01AG062285, R01AG062167). The Mayo Clinic Study of Aging and Mayo Alzheimer’s Disease Research Center was supported by the National Institute on Aging (R37AG011378, R01AG041851, U01AG006786, RF1AG069052, R01AG056366, RF1AG061900), National Institute of Health (P30AG062677), and the Carl Angus Desantis Foundation. No funding source had a role in design and conduct of the study, collection, management, analysis, and interpretation of the data, preparation, review, or approval of the manuscript, or decision to submit the manuscript for publication.

We thank NCRAD for performing the ALZpath pTau217 assays and *APOE* genotyping for the CAM study. We also thank Joshua Bornhorst, PhD, Alicia Algeciras-Schimnich, PhD, and Ronald Petersen MD, PhD, for providing the MCSA data utilized in the present study. Scott R. French and Craig C. Weinkauf MD, PhD, had full access to all data utilized in the study and take responsibility for the integrity of the data and data analysis.

*The Health and Aging Brain Study (HABS-HD) Study Team

*HABS-HD MPIs: Sid E O’Bryant, Kristine Yaffe, Arthur Toga, Robert Rissman, & Leigh Johnson; and the HABS-HD Investigators: Meredith Braskie, Kevin King, James R Hall, Melissa Petersen, Raymond Palmer, Robert Barber, Yonggang Shi, Fan Zhang, Rajesh Nandy, Roderick McColl, David Mason, Bradley Christian, Nicole Phillips, Stephanie Large, Joe Lee, Badri Vardarajan, Monica Rivera Mindt, Amrita Cheema, Lisa Barnes, Mark Mapstone, Annie Cohen, Amy Kind, Ozioma Okonkwo, Raul Vintimilla, Zhengyang Zhou, Michael Donohue, Rema Raman, Matthew Borzage, Michelle Mielke, Beau Ances, Ganesh Babulal, Jorge Llibre-Guerra, Carl Hill and Rocky Vig.

**Alzheimer’s Disease Neuroimaging Initiative Study Team

**Data used in preparation of this article were obtained from the Alzheimer’s Disease Neuroimaging Initiative (ADNI) database (adni.loni.usc.edu). As such, the investigators within the ADNI contributed to the design and implementation of ADNI and/or provided data but did not participate in the analysis or writing of this report. A complete listing of ADNI investigators can be found at: http://adni.loni.usc.edu/wpcontent/uploads/how_to_apply/ADNI_Acknowledgement_List.pdf

## DISCLOSURES

### Ethics Approval

HABS-HD protocols are approved by the University of North Texas Health Science Center Institutional Review Board (IRB). WRAP protocols are approved by the University of Wisconsin-Madison IRB. CAM protocols are approved by the IRB (1606653257) at the University of Arizona. ADNI protocols are approved by IRBs at each study site. The MCSA and Mayo Clinic ADRC protocols are approved by the IRB of Mayo Clinic (IRB #14-004401 and IRB #712-98). All participants provided written informed consent and experiments were conducted in accordance with the Declaration of Helsinki.

### Consent to Participate

All subjects or their legal representatives signed written informed consent.

### Consent for Publication

All authors listed on this manuscript are in agreement with the findings and their interpretation and provide consent for publication of this manuscript.

