## Supplemental Material for "Renal function adjusted pTau217 improves diagnostic performance and cost-efficiency for detection of amyloid pathology"

**Supplemental Material: Plasma pTau217 adjustment for renal function reduces diagnostic uncertainty for amyloid pathology**

**eFigure 1.** Study selection flowchart. **(Page 2)**

**eFigure 2:** Association between CKD staging and pTau217 stratified by Aβ PET status. **(Page 3)**

**eFigure 3.** Differences in renal function do not correlate with Aβ pathology. **(Page 4)**

**eFigure 4:** Log-Log regression better explains variance in pTau217 due to renal function compared to linear regression. **(Page 5)**

**eFigure 5:** eGFR-adjusted pTau217 is unaffected by differences in renal function and correlates with unadjusted pTau217. **(Page 6)**

**eFigure 6:** Diagnostic performance of pTau217 and eGFR-adjusted pTau217 stratified by pTau217/PET interval. **(Page 7)**

**eFigure 7:** eGFR-adjusted pTau217 improves diagnostic performance for Aβ PET in the independent MCSA validation cohort **(Page 8)**

**eFigure 8:** Diagnostic performance of eGFR-adjusted pTau217 stratified by pTau217/creatinine interval. **(Page 9)**

**eTable 1:** Cohort-specific cutoffs for Aβ PET positivity and pTau217. **(Page 10)**

**eTable 2:** Summary of individual cohort characteristics. **(Pages 11-12)**

**eTable 3:** Summary of diagnostic performance metrics for pTau217 and eGFR-adjusted pTau217. **(Page 13)**

**eTable 4:** Summary of confusion matrices for pTau217 and eGFR-adjusted pTau217. **(Page 14)**

**eFigure 1) Cohort selection flowcharts.** Participants with available plasma pTau217, creatinine measurements for calculation of eGFR, and Aβ PET were included. Aβ PET was not performed in the CAM cohort. Abbreviations: HABS-HD, Health and Aging Brain Study: Health Disparities; eGFR, estimated glomerular filtration rate; PET, positron emission tomography; ADNI, Alzheimer’s Disease Neuroimaging Initiative; WRAP, Wisconsin Registry for Alzheimer’s Prevention; CAM, Carotids and Minds; Aβ, amyloid-beta.

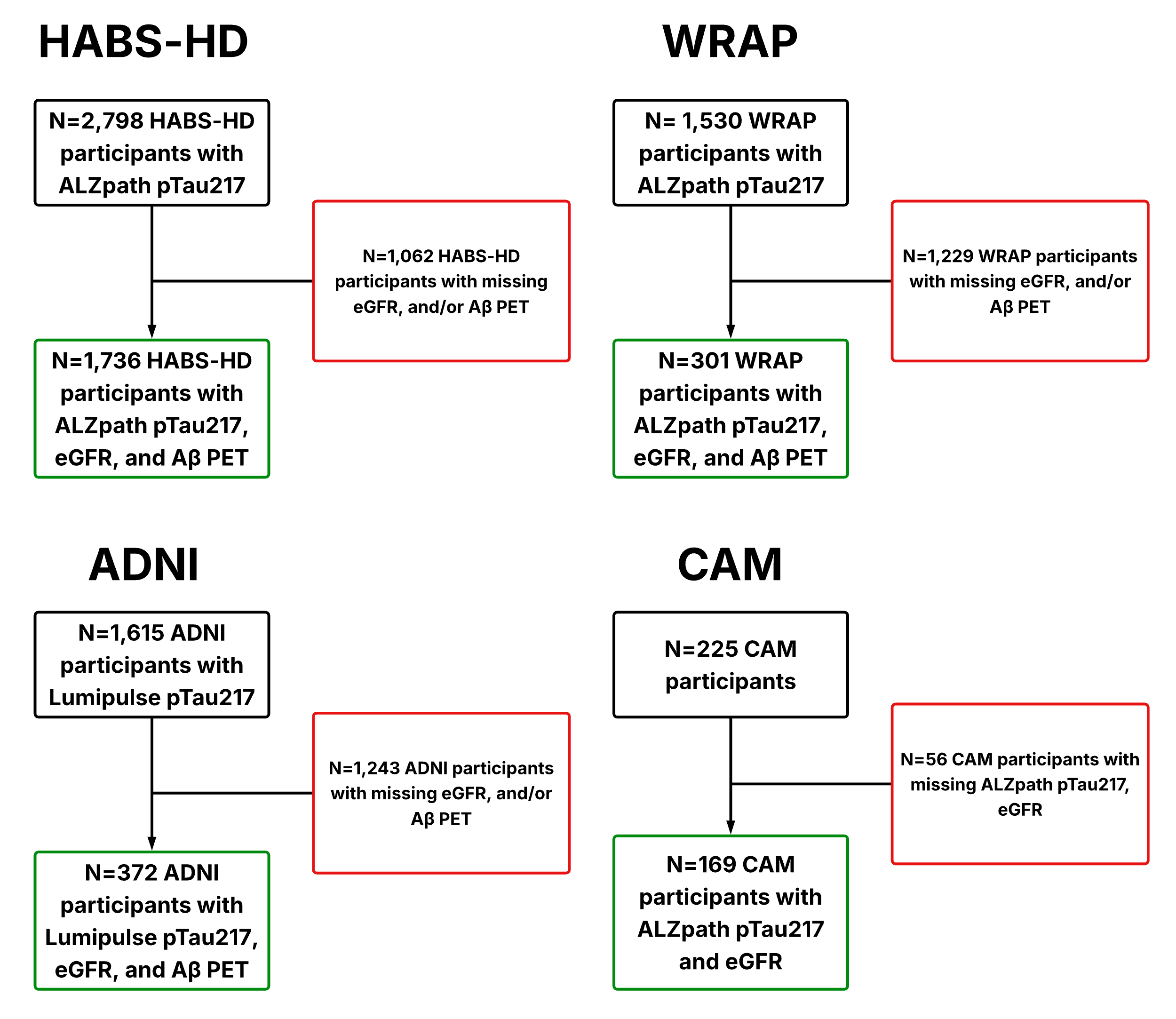

**eFigure 2: Association between CKD staging and pTau217 stratified by Aβ PET status.** Plots depict pTau217 levels across CKD stages stratified by Aβ PET status, assessed using ANOVA and linear regression. Adjusted regression analyses included the following covariates: age, sex, race, ethnicity, BMI (not recorded in ADNI), APOE4 carriership, hypertension, hyperlipidemia, diabetes, smoking (not recorded in ADNI/WRAP), stroke, cognitive status, interval between pTau217 and creatinine, and global Aβ SUVR/DVR. Abbreviations: CKD, chronic kidney disease; Aβ, amyloid-beta; PET, positron emission tomography; HABS-HD, Health and Aging Brain Study: Health Disparities; WRAP, Wisconsin Registry for Alzheimer’s Prevention; ADNI, Alzheimer’s Disease Neuroimaging Initiative; BMI, body mass index; APOE4, apolipoprotein E ε4; SUVR, standardized uptake value ratio; DVR, distribution volume ratio.

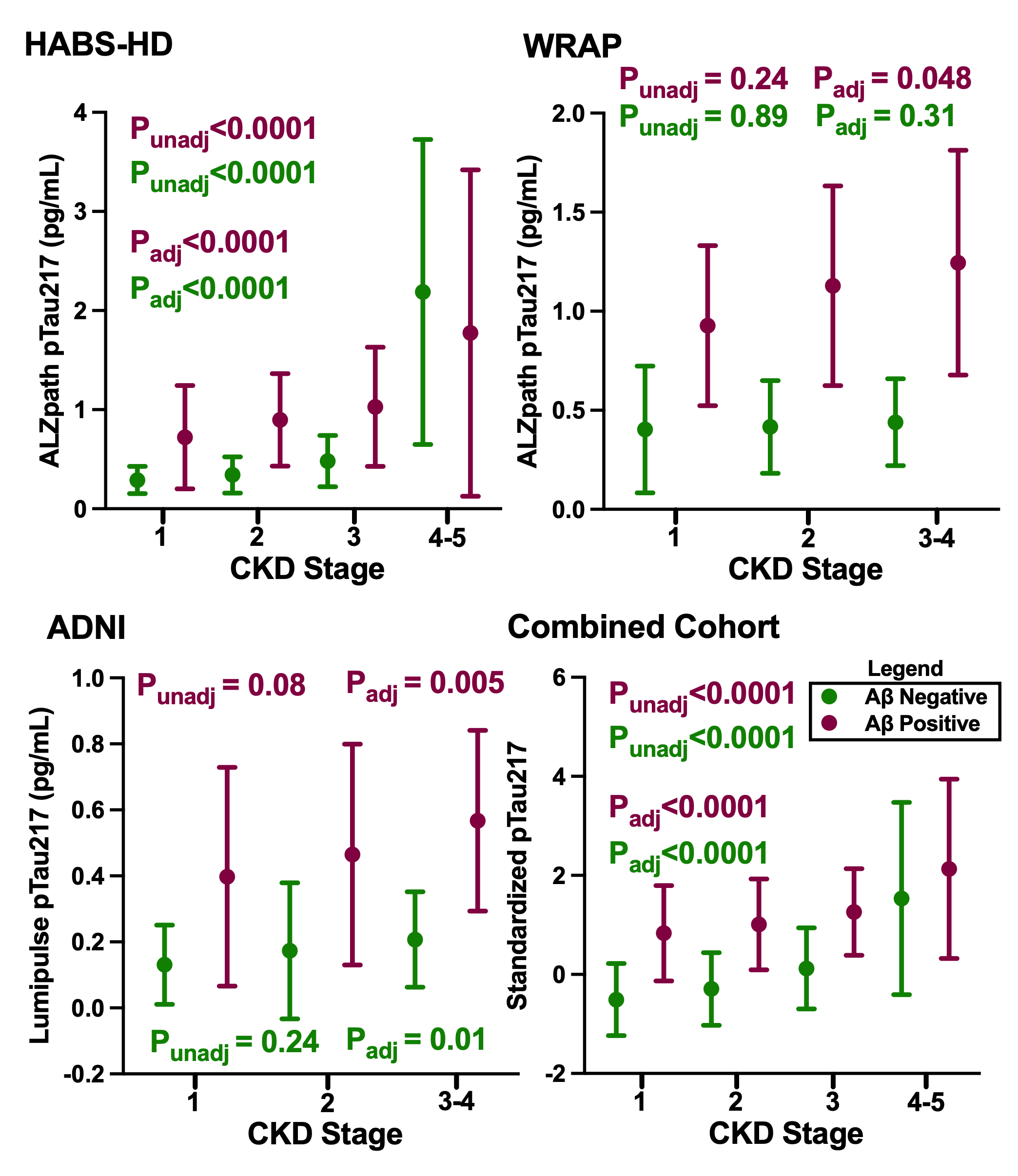

**eFigure 3: Differences in renal function do not correlate with Aβ pathology.** Forest plot depicts cohort-specific associations between eGFR and Aβ SUVR/DVR in unadjusted (blue) and adjusted (red) linear regression analyses. Dots/triangles represent the eGFR beta-estimate and bars represent 95% confidence intervals. Insets depict Aβ SUVR/DVR stratified by CKD stage, assessed using ANOVA and linear regression. Dots represent the mean and bars represent standard deviation. Adjusted regression analyses included the following covariates: age, sex, race, ethnicity, BMI (not recorded in ADNI), APOE4 carriership, hypertension, hyperlipidemia, diabetes, smoking (not recorded in ADNI/WRAP), stroke, and cognitive status. Abbreviations: Aβ, amyloid-beta; HABS-HD, Health and Aging Brain Study: Health Disparities; WRAP, Wisconsin Registry for Alzheimer’s Prevention; ADNI, Alzheimer’s Disease Neuroimaging Initiative; SUVR, standardized uptake value ratio; CKD, chronic kidney disease; DVR, distribution volume ratio, eGFR, estimated glomerular filtration rate; BMI, body mass index; APOE4, apolipoprotein E ε4.

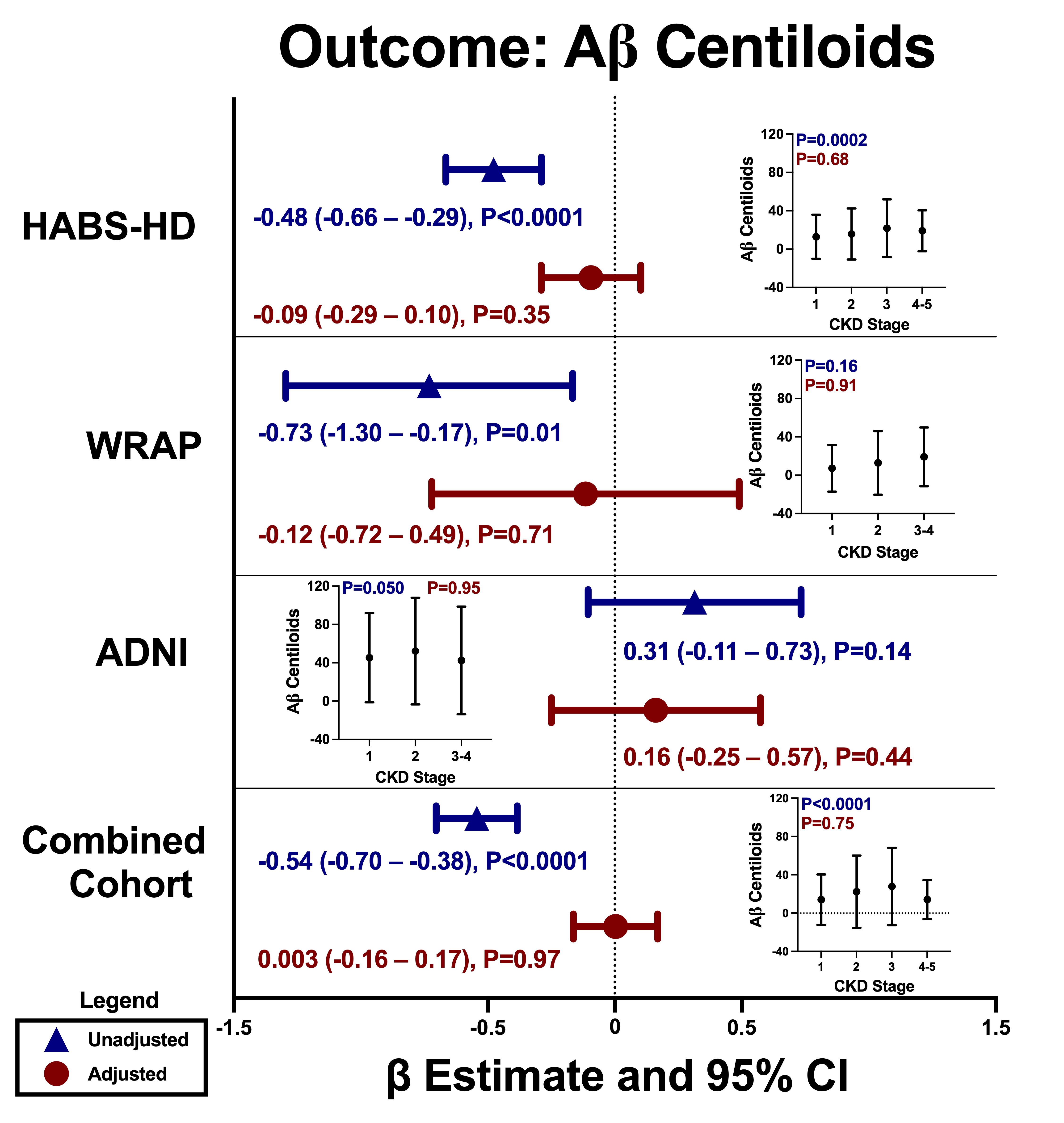

**eFigure 4: Log-Log regression better explains variance in pTau217 due to renal function compared to linear regression.** Q-Q plots are shown for linear regression and log-log regression models with eGFR as the predictor and pTau217 as the outcome. Abbreviations: HABS-HD, Health and Aging Brain Study: Health Disparities; WRAP, Wisconsin Registry for Alzheimer’s Prevention; ADNI, Alzheimer’s Disease Neuroimaging Initiative; CAM, Carotids and Minds

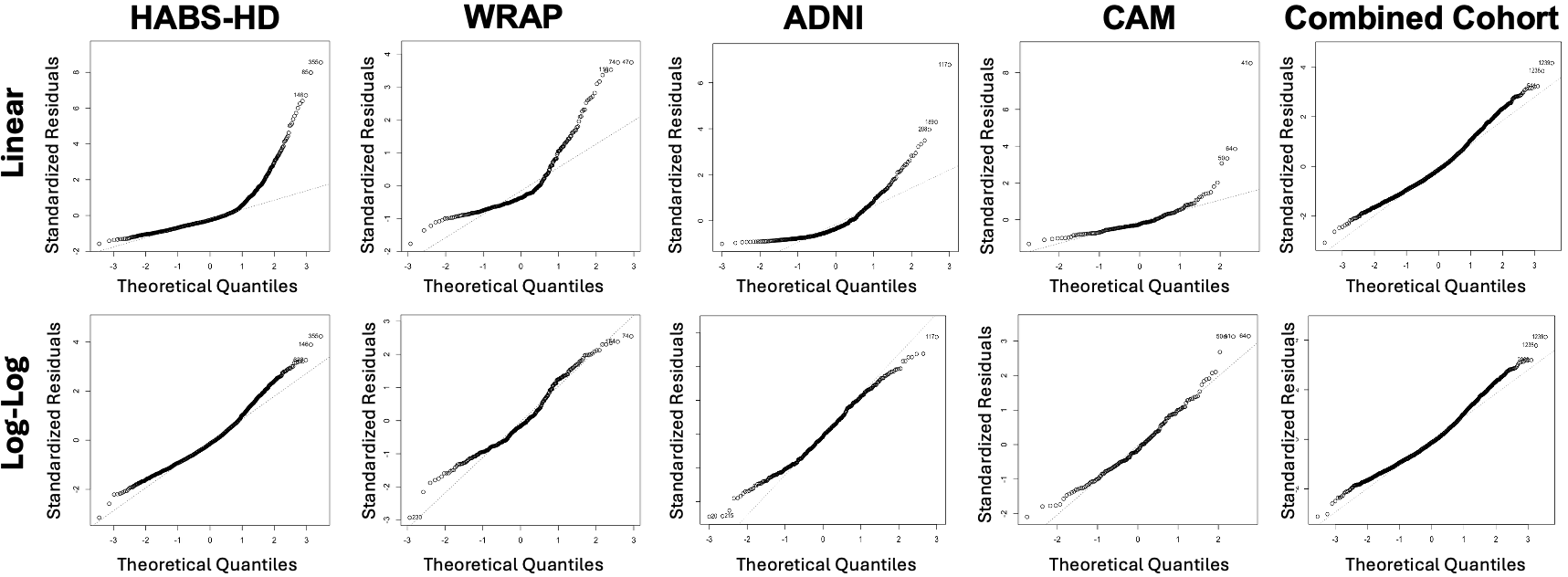

**eFigure 5: eGFR-adjusted pTau217 is unaffected by differences in renal function and correlates with unadjusted pTau217.** The plots on the top row depict eGFR-adjusted pTau217 levels stratified by CKD stages, assessed using ANOVA. Dots represent the mean and bars represent standard deviation. A regression line is shown in blue. The scatterplots on the middle row depict Pearson’s correlation results between eGFR and eGFR-adjusted pTau217. The scatterplots on the bottom row depict Pearson’s correlation results between unadjusted pTau217 and eGFR-adjusted pTau217. Each dot represents a single participant, and a blue exponential best-fit line is shown in blue. Abbreviations: eGFR, estimated glomerular filtration rate; HABS-HD, Health and Aging Brain Study: Health Disparities; CKD, chronic kidney disease; WRAP, Wisconsin Registry for Alzheimer’s Prevention; ADNI, Alzheimer’s Disease Neuroimaging Initiative; CAM, Carotids and Minds.

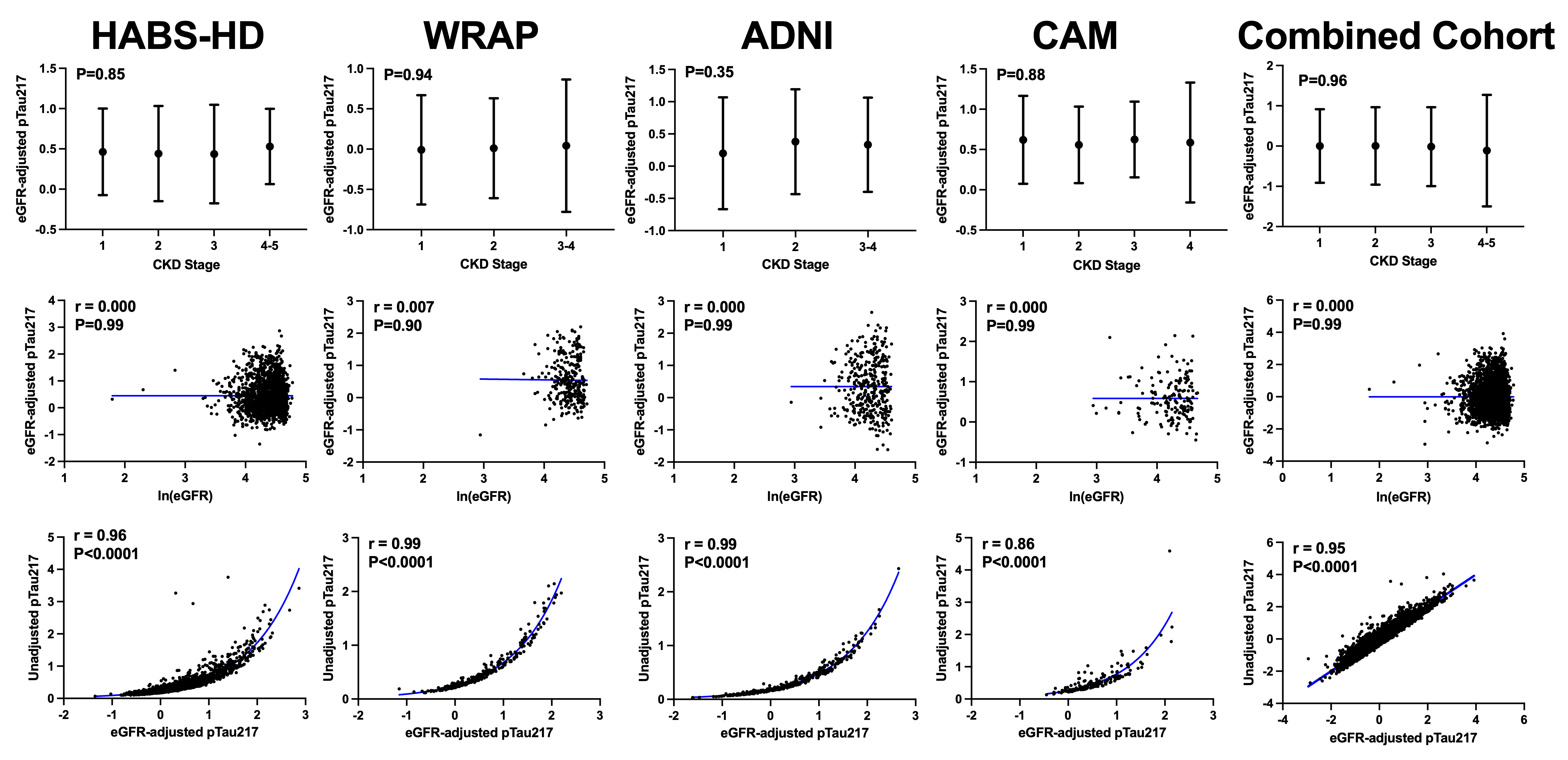

**eFigure 6: Diagnostic performance of pTau217 and eGFR-adjusted pTau217 stratified by pTau217/PET interval.** Receiver operating characteristic curves for unadjusted pTau217 (blue) and eGFR-adjusted pTau217 (red) derived from logistic regression analyses adjusted for age, sex, race, ethnicity, and APOE4 carriership are shown for the combined discovery cohort stratified by a pTau217/PET interval cutoff of 90 days. Abbreviations: PET, positron emission tomography; eGFR, estimated glomerular filtration rate; APOE4, apolipoprotein E ε4.

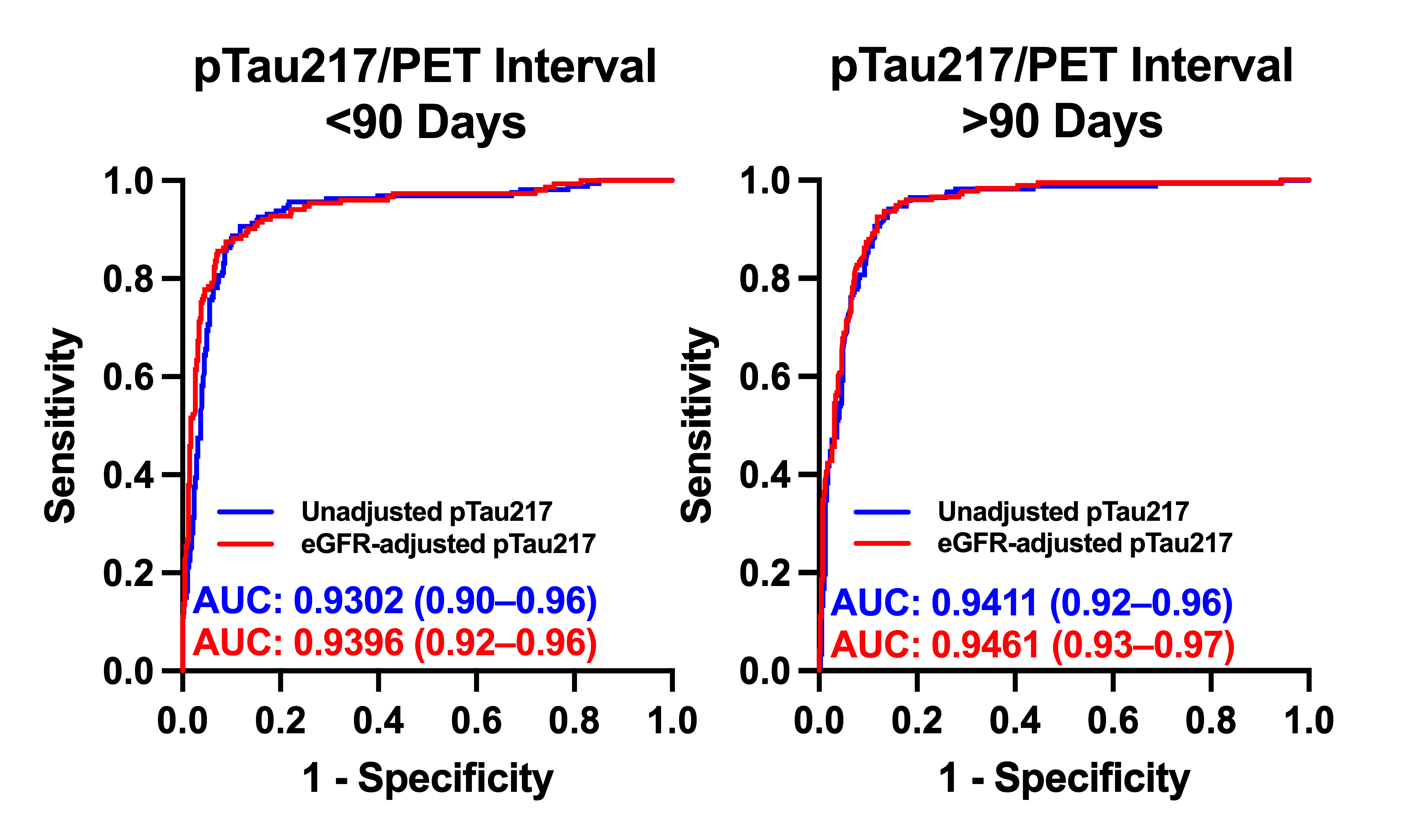

**eFigure 7:** **eGFR-adjusted pTau217 improves diagnostic performance for Aβ PET in the independent MCSA validation cohort.** Receiver operating characteristic curve derived from multivariate logistic regression adjusted for age, sex, race, ethnicity, and APOE4 carriership are shown for unadjusted pTau217 (blue) and eGFR-adjusted pTau217 (red). Abbreviations: Aβ, amyloid-beta; PET, positron emission tomography; MCSA, Mayo Clinic Study of Aging; APOE4, apolipoprotein E ε4.

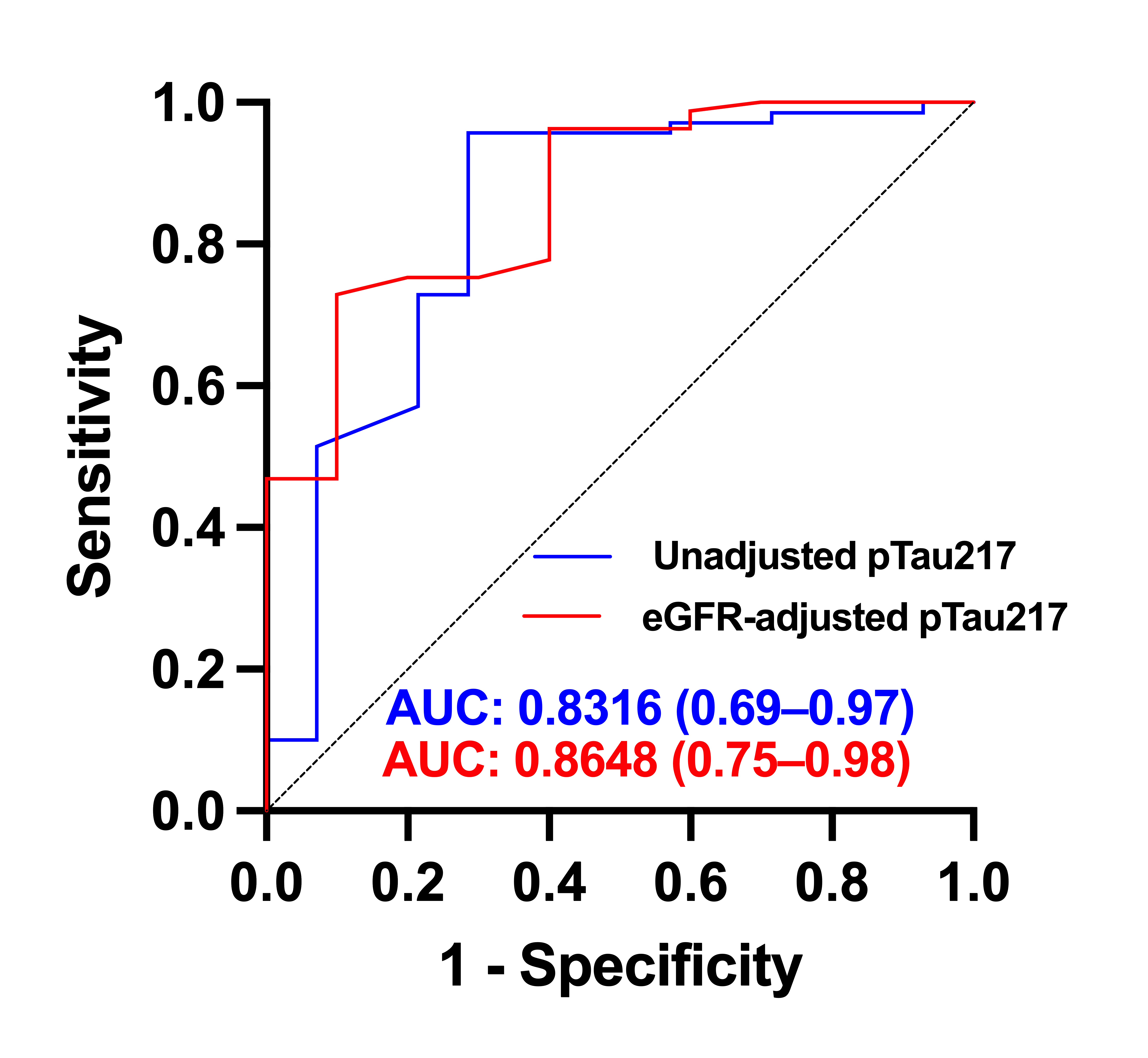

**eFigure 8: Diagnostic performance of eGFR-adjusted pTau217 stratified by pTau217/creatinine interval.** Receiver operating characteristic curves for eGFR-adjusted pTau217 derived from logistic regression analyses adjusted for age, sex, race, ethnicity, and APOE4 carriership are shown for the combined discovery cohort stratified by a pTau217/creatinine interval cutoff of 90 days. Abbreviations: PET, positron emission tomography; eGFR, estimated glomerular filtration rate; APOE4, apolipoprotein E ε4.

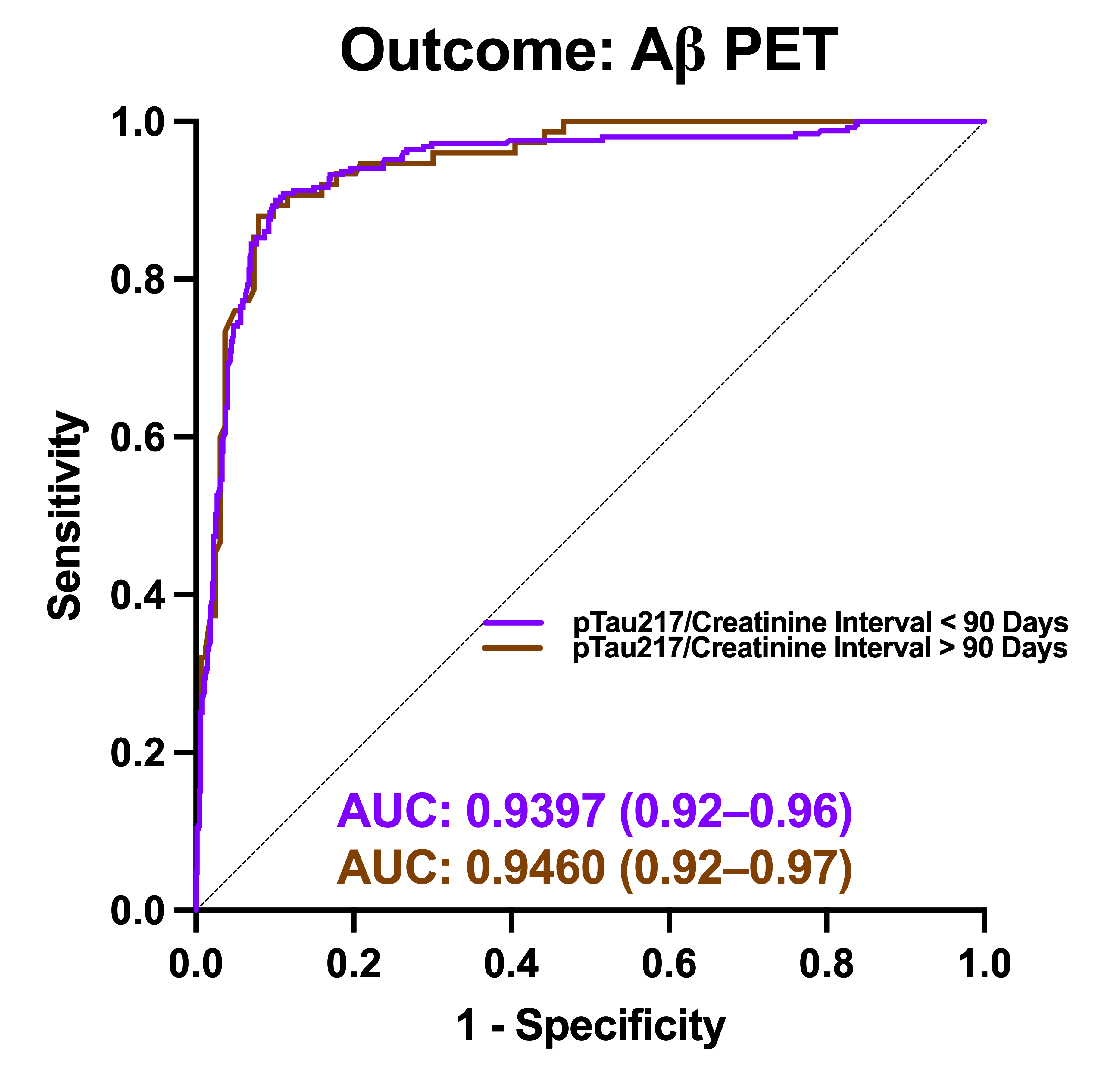

**eTable 1:** **Cohort-Specific cutoffs for Aβ PET positivity, pTau217, and eGFR-adjusted pTau217**

| **Biomarker** | **HABS-HD** | **WRAP** | **ADNI** | **Combined Discovery Cohort** |
| --- | --- | --- | --- | --- |
| **Aβ PET Positivity** | Global SUVR >1.10 | Global DVR > 1.2 | Global SUVR >1.11 | CL >23 |
| **pTau217** | <0.241 pg/mL;  >0.675 pg/mL | <0.425 pg/mL;  >1.00 pg/mL | <0.1635 pg/mL;  >0.368 pg/mL | < -0.626;  >0.980 |
| **eGFR-adjusted pTau217** | <0.1389; >1.088 | <0.5068; >1.405 | <-0.143; >0.530 | < -0.510; >1.004 |
| Aβ PET imaging was performed using [^18^F]FBB (HABS-HD), [^18^F]FBP (ADNI), and [^11^C]PiB (WRAP). Positivity was defined in all cohorts by centiloids >23. pTau217 was performed using ALZpath (HABS-HD and WRAP) and Lumipulse (ADNI) assays. Unadjusted pTau217 and eGFR pTau217 three-range cutoffs for Aβ PET positivity were defined within each cohort by selecting upper and lower cutoffs with 95% specificity and sensitivity, respectively. Abbreviations: Aβ, amyloid-beta; PET, positron emission tomography; CL, centiloids; eGFR, estimated glomerular filtration rate; HABS-HD, Health and Aging Brain Study: Health Disparities; WRAP, Wisconsin Registry for Alzheimer’s Prevention; ADNI, Alzheimer’s Disease Neuroimaging Initiative; SUVR, standardized uptake value ratio; DVR, amyloid distribution volume ratio. | | | | |

**eTable 2: Summary of individual cohort characteristics.**

| **Characteristic** | **HABS-HD**  **(N=1736)** | **WRAP**  **(N=301)** | **ADNI**  **(N=372)** | **CAM (N=169)** | **MCSA (N=202)** |
| --- | --- | --- | --- | --- | --- |
| **Age** | 66.0 (8.7) | 65.3 (7.7) | 79.0 (7.0) | 72.3 (7.4) | 78.0 (8.7) |
| **Range** | 50–90 | 46–86 | 56–98 | 50–85 | 56–90 |
| **Female** | 1115 (64.2) | 212 (70.4) | 173 (46.5) | 72 (42.6) | 76 (37.8) |
| **Education Years** | 13.8 (4.0) | 16.5 (2.8) | 16.4 (2.7) | 14.5 (2.8) | 14.4 (2.8) |
| **Race** |  |  |  |  |  |
| **White** | 1208 (69.6) | 282 (93.7) | 337 (90.6) | 164 (97.0) | 198 (98.5) |
| **Black** | 525 (30.2) | 15 (5.0) | 27 (7.3) | 0 (0) | 2 (1.0) |
| **Asian** | 1 (0.06) | 1 (0.3) | 8 (2.1) | 3 (1.8) | 1 (0.5) |
| **Alaska Native** | 7 (0.4) | 0 (0) | 0 (0) | 0 (0) | 0 (0) |
| **BMI** | 30.9 (7.0) | 28.4 (5.8) | NA | 27.2 (5.1) | 28.1 (4.9) |
| **Hispanic** | 565 (32.5) | 4 (1.3) | 12 (3.2) | 20 (11.8) | 0 (0) |
| **APOE4 Carrier** | 522 (30.1) | 112 (37.2) | 153 (41.1) | 46 (27.2) | 75 (37.5) |
| **MCI/AD*^a^*** | 455 (26.2) | 8 (2.7) | 157 (42.2) | 102 (60.4) | 93 (46.3) |
| **Aβ PET Positive*^b^*** | 321 (18.5) | 57 (18.9) | 208 (55.9) | NA | 127 (63.2) |
| **Days Between pTau217 & PET** | 282.8 (446.0) | 1970.7 (1821.1) | 483.2 (901.3) | NA | 57.6 (35.3) |
| **Range** | 2–2459 | 0–5424 | 0–4786 | NA | 0–132 |
| **Smoking*^c^*** | 125 (7.2) | NA | NA | 95 (56.2) | 73 (44.0) |
| **Hypertension*^c^*** | 1159 (66.8) | 97 (32.2) | 187 (50.3) | 114 (67.5) | 131 (65.2) |
| **Hyperlipidemia*^c^*** | 1185 (68.3) | 171 (56.8) | 218 (58.6) | 129 (76.3) | 131 (65.2) |
| **Diabetes*^c^*** | 455 (26.2) | 23 (7.6) | 40 (10.8) | 45 (26.6) | 84 (41.8) |
| **Stroke^c^** | 78 (4.5) | 9 (3.0) | 6 (1.6) | 28 (16.6) | 11 (5.5) |
| **CKD^d^** | 208 (12.0) | 17 (5.6) | 88 (23.7) | 42 (24.9) | 86 (42.8) |
| **Creatinine (mg/dL)** | 0.90 (0.32) | 0.86 (0.23) | 0.99 (0.25) | 1.06 (0.39) | 1.16 (0.32) |
| **Range** | 0.4–7.69 | 0.48–3.40 | 0.48–2.35 | 0.5–3.25 | 0.64–2.54 |
| **eGFR (mL/min/1.73m^2^)** | 81.7 (17.2) | 83.3 (14.5) | 71.0 (15.5) | 72.0 (19.8) | 62.3 (16.3) |
| **Range** | 6–119 | 19–111 | 19–100 | 19–107 | 25–91 |
| **≥90 (CKD Stage 1)** | 698 (40.2) | 116 (38.5) | 50 (13.4) | 37 (21.9) | 11 (5.5) |
| **60–89 (CKD Stage 2)** | 830 (47.8) | 168 (55.8) | 234 (62.9) | 90 (53.3) | 105 (52.2) |
| **30–59 (CKD Stage 3)** | 202 (11.6) | 16 (5.3) | 87 (23.4) | 36 (21.3) | 80 (39.8) |
| **15–29 (CKD Stage 4)** | 4 (0.2) | 1 (0.3) | 1 (0.3) | 6 (3.6) | 6 (2.5) |
| **<15 (CKD Stage 5)** | 2 (0.1) | 0 (0) | 0 (0) | 0 (0) | 0 (0) |
| **Days Between pTau217 & eGFR*^e^*** | NA | 2742.5 (1853.4) | 1577.6 (2132.1) | NA | NA |
| **Range** | NA | 0–6552 | 0–7012 | NA | NA |
| Continuous data are shown as mean (SD), while categorical data are shown as count (%). ^a^Defined by clinical diagnosis and/or cognitive impairment as assessed by the Clinical Dementia Rating or the Montreal Cognitive Assessment. ^b^Defined by Aβ PET centiloids >23. PET imaging was unavailable in CAM. ^c^Defined by the presence of a clinical diagnosis or taking associated medications. ^d^Defined by eGFR<60 mL/min/1.73m^2^. ^e^pTau217 and eGFR were assessed during the same visit in CAM and HABS-HD. One participant was missing APOE, while 35 participants were missing smoking status in MCSA. Abbreviations: HABS-HD, Health and Aging Brain Study: Health Disparities; WRAP, Wisconsin Registry for Alzheimer’s Prevention; ADNI, Alzheimer’s Disease Neuroimaging Initiative; CAM, Carotids and Minds; MCSA, Mayo Clinic Study of Aging; BMI, body mass index; APOE4, apolipoprotein E ε4; MCI, mild cognitive impairment; AD, Alzheimer’s disease; Aβ, amyloid-beta; PET, positron emission tomography; CKD, chronic kidney disease; eGFR, estimated glomerular filtration rate; SUVR, standardized uptake value ratio; DVR, distribution volume ratio. | | | | | |

**eTable 3: Summary of diagnostic performance metrics for pTau217 and eGFR-adjusted pTau217**

| **Cohort** | **Biomarker** | **Sensitivity (%)** | **Specificity (%)** | **NPV (%)** | **PPV (%)** | **Accuracy (%)** | **AUC** | **Intermediate N (%)** |
| --- | --- | --- | --- | --- | --- | --- | --- | --- |
| **HABS-HD**  **(N=1736)** | pTau217 | 93.49 | 88.97 | 97.05 | 77.91 | 90.30 | 0.9450 | 1004 (57.8) |
|  | eGFR-adjusted pTau217 | 90.19 | 90.68 | 96.41 | 76.89 | 90.55 | 0.9473 | 900 (51.8) |
| **WRAP**  **(N=301)** | pTau217 | 84.85 | 95.56 | 97.18 | 77.78 | 93.90 | 0.9777 | 88 (29.2) |
|  | eGFR-adjusted pTau217 | 80.65 | 96.59 | 96.59 | 80.65 | 94.20 | 0.9781 | 94 (31.2) |
| **ADNI**  **(N=372)** | pTau217 | 86.92 | 90.83 | 86.51 | 91.13 | 88.80 | 0.9166 | 122 (32.8) |
|  | eGFR-adjusted pTau217 | 91.89 | 89.66 | 89.66 | 91.89 | 90.91 | 0.9325 | 108 (29.0) |
| **Combined Discovery Cohort (N=2409)** | pTau217 | 88.55 | 88.54 | 94.71 | 76.96 | 88.55 | 0.9348 | 1309 (54.3) |
|  | eGFR-adjusted pTau217 | 85.89 | 91.11 | 94.28 | 79.10 | 89.64 | 0.9428 | 1251 (51.9) |
| **MCSA Validation Cohort** **(N=202)** | pTau217 | 91.43 | 71.43 | 62.50 | 94.12 | 88.10 | 0.8316 | 118 (58.7) |
|  | eGFR-adjusted pTau217 | 97.53 | 40.00 | 66.67 | 92.94 | 91.21 | 0.8648 | 111 (55.2) |
| **Classification metrics of unadjusted and eGFR-adjusted pTau217 derived from multivariable logistic regressions with Aβ positivity as the outcome are shown. Regressions were adjusted for age, sex, race, ethnicity, and *APOE* genotype. Cutoff values are listed in Supplemental Table 1. Abbreviations:** HABS-HD, Health and Aging Brain Study: Health Disparities; WRAP, Wisconsin Registry for Alzheimer’s Prevention; ADNI, Alzheimer’s Disease Neuroimaging Initiative; eGFR, estimated glomerular filtration rate; NPV, negative predictive value; PPV, positive predictive value; AUC, area under the curve; APOE4, apolipoprotein E ε4 | | | | | | | | |

**eTable 4: Summary of confusion matrices for pTau217 and eGFR-adjusted pTau217**

| **Cohort** | **Biomarker** | **True Positive**  **N (%)** | **False Negative**  **N (%)** | **True Negative**  **N (%)** | **False Positive**  **N (%)** | **Intermediate**  **N (%)** |
| --- | --- | --- | --- | --- | --- | --- |
| **HABS-HD (N=1736)** | pTau217 | 201 (11.6) | 14 (0.8) | 460 (26.5) | 57 (3.3) | 1004 (57.8) |
|  | eGFR-adjusted pTau217 | 193 (11.1) | 21 (1.2) | 564 (32.5) | 58 (3.3) | 900 (51.8) |
| **WRAP**  **(N=301)** | pTau217 | 28 (9.3) | 5 (1.7) | 172 (57.1) | 8 (2.7) | 88 (29.2) |
|  | eGFR-adjusted pTau217 | 25 (8.3) | 6 (2.0) | 170 (56.5) | 6 (2.0) | 94 (31.2) |
| **ADNI**  **(N=372)** | pTau217 | 113 (30.4) | 17 (4.6) | 109 (29.3) | 11 (2.9) | 122 (32.8) |
|  | eGFR-adjusted pTau217 | 136 (36.6) | 12 (3.2) | 104 (28.0) | 12 (3.2) | 108 (29.0) |
| **Combined Discovery Cohort (N=2409)** | pTau217 | 294 (12.2) | 38 (1.6) | 680 (28.2) | 88 (3.7) | 1309 (54.3) |
|  | eGFR-adjusted pTau217 | 280 (11.6) | 46 (1.9) | 758 (31.5) | 74 (3.1) | 1251 (51.9) |
| **MCSA Validation Cohort** **(N=202)** | pTau217 | 64 (31.6) | 6 (3.0) | 10 (5.0) | 4 (2.0) | 118 (58.4) |
|  | eGFR-adjusted pTau217 | 79 (39.1) | 2 (1.0) | 4 (2.0) | 6 (3.0) | 111 (54.9) |
| **Confusion matrices of unadjusted and eGFR-adjusted pTau217 derived from multivariable logistic regressions with Aβ positivity as the outcome are shown. Regressions were adjusted for age, sex, race, ethnicity, and *APOE* genotype. Cutoff values are listed in Supplemental Table 1. Abbreviations:** HABS-HD, Health and Aging Brain Study: Health Disparities; WRAP, Wisconsin Registry for Alzheimer’s Prevention; ADNI, Alzheimer’s Disease Neuroimaging Initiative; eGFR, estimated glomerular filtration rate | | | | | | |
